# Normobaric Hyperoxia Combined with Intravenous Thrombolysis in Patients with Acute Ischemic Stroke

**DOI:** 10.64898/2026.12.07.26369812

**Authors:** Zhijun Tan, Ying Liang, Hetao Bian, Xunming Ji

**Author notes:** Corresponding author: Xunming Ji, M.D., Ph.D, Beijing Institute for Brain Disorders, Capital Medical University, Beijing 100069, China; Center for Neurocardiology, Xuanwu Hospital of Capital Medical University, Beijing 100053.

## Abstract

OPENS-3 is a prospective, multicenter, randomized, controlled, open-label, blinded-endpoint (PROBE) trial involving 1,230 patients with acute ischemic stroke, designed to evaluate the efficacy and safety of normobaric hyperoxia (NBO) combined with standard intravenous thrombolysis (IVT). Participants were randomized in a 1:1 ratio to receive NBO or control treatment. The primary outcome is the utility-weighted modified Rankin Scale (UW-mRS) score at 90 days. Efficacy analyses will follow the intention-to-treat principle, with prespecified statistical methods for primary and secondary outcomes, safety outcomes, and missing data. The trial is registered at ClinicalTrials.gov (NCT05965687).

## 1 Administrative information

### 1.1 Trial identifier

Trial Protocol Number: OPENS-3, Version 7.0, Date **19 March 2024**

ClinicalTrial.gov registry identifier: NCT05965687

### 1.2 Revision history

| Version | Date | Details |
|---|---|---|
| 1.0 | 11 November 2026 | Statistical Analysis Plan finalized prior to database lock |

### 1.3 Contributors to the statistical analysis plan

#### 1.3.1 Roles and Contribution

| Name | Affiliation | Role | SAP contribution |
|---|---|---|---|
| Zhijun Tan | Fourth Military Medical University | Study statistician | Reviewed draft and revisions |
| Ying Liang | Fourth Military Medical University | Associate statistician | Prepared initial draft |
| Hetao Bian | Beijing Institute for Brain Disorders, Capital Medical University | Investigator | Reviewed draft and revisions |
| Xunming Ji | Beijing Institute for Brain Disorders, Capital Medical University | Principal Investigator | Reviewed and approved final version |

#### 1.3.2 Approval

This statistical analysis plan (SAP) provides a technical and detailed description of the planned statistical analyses for the OPENS-3 trial: Normobaric Hyperoxia Combined with Intravenous Thrombolysis Treatment in Patients with Acute Ischemic Stroke.

This SAP should be read in conjunction with the final approved study protocol. It specifies the analysis populations, statistical principles, handling of missing data, and planned analyses for the primary efficacy outcome, secondary efficacy outcomes, safety outcomes, and prespecified subgroup analyses. Any deviation from this SAP after database lock and treatment unblinding will be documented and justified in the final statistical report.

The following signatories have approved this plan as the final version. They consider that the plan complies with the requirements of the protocol and ICH-E9 principles, and confirm that it clarifies the overall intent of the statistical analyses and the analysis methods, and that it was developed in a completely blinded manner.

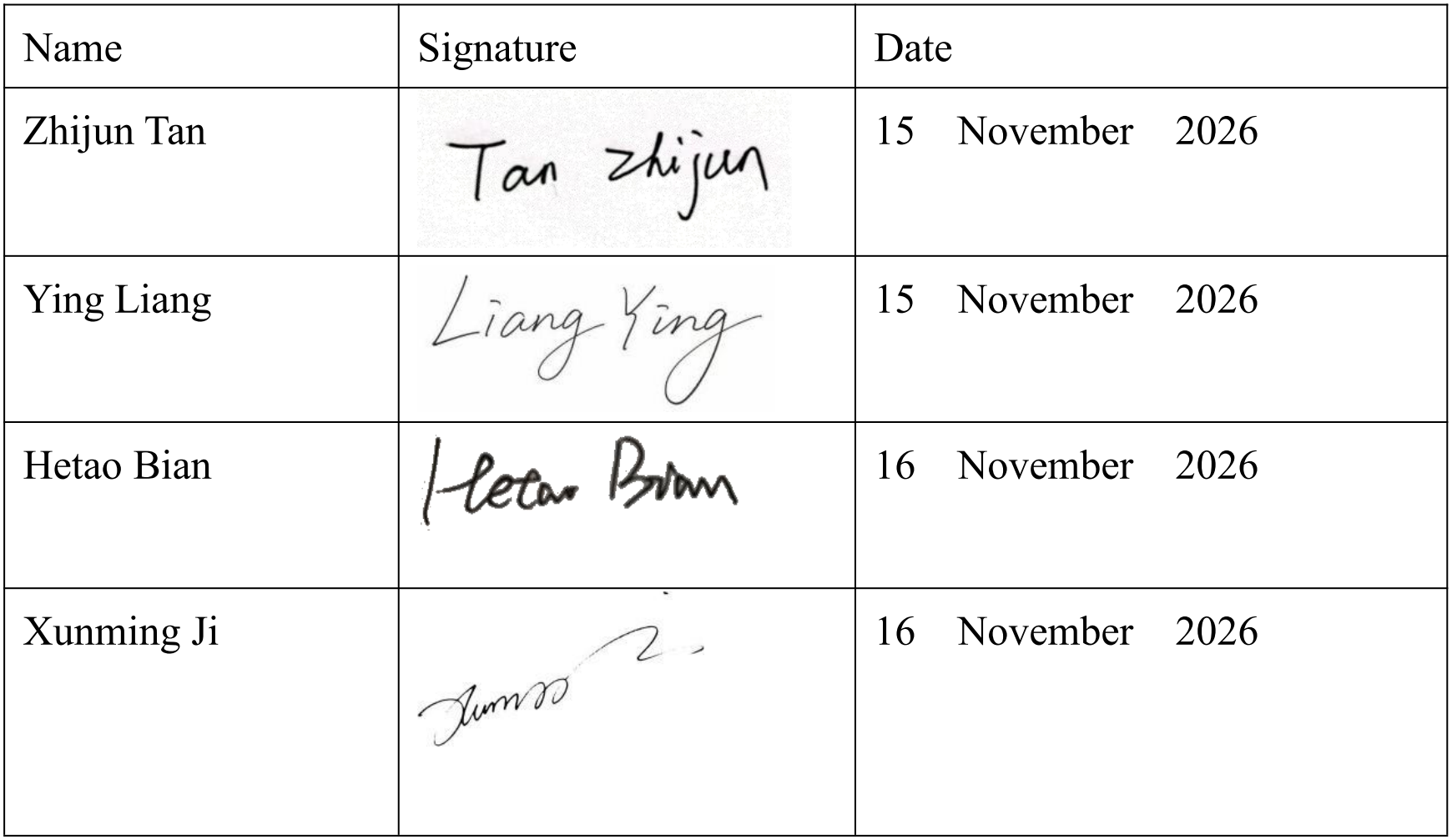

| Name | Signature | Date |
|---|---|---|
| Zhijun Tan | Tan Zhijun | 15 November 2026 |
| Ying Liang | Liang Ying | 15 November 2026 |
| Hetao Bian | Hetao Bian | 16 November 2026 |
| Xunming Ji | [illegible] | 16 November 2026 |

## 2 Introduction

### 2.1 Study summary

OPENS-3 is a prospective, multicenter, randomized, controlled, open-label, blinded-endpoint trial using a PROBE design. Eligible patients with acute ischemic stroke who are planned to receive standard IVT within 4.5 hours of symptom onset will be randomized in a 1:1 ratio to either the NBO group or the control group. All participants will receive IVT according to current clinical guidelines.

Participants in the NBO group will receive 100% oxygen at a flow rate of 10 L/min through a sealed non-rebreathing oxygen reservoir mask for 4 hours, starting simultaneously with IVT. Participants in the control group will receive low-flow oxygen at 1 L/min through a nasal cannula for the same 4-hour period.

The objective of OPENS-3 is to evaluate whether normobaric hyperoxia (NBO) administered concurrently with standard intravenous thrombolysis (IVT) improves functional outcomes without compromising safety in patients with acute ischemic stroke treated within 4.5 hours of symptom onset.

### 2.2 Study population

This study enrolled patients with acute ischemic stroke.

#### 2.2.1 Inclusion criteria

Patients who meet all of the following criteria are eligible for inclusion in the study:

- AIS patients who undergo IVT within 4.5 hours after onset are screened for inclusion in this study;
- Age≥18 years;
- diagnosed AIS according to the Chinese Guidelines for the Diagnosis and Treatment of Acute Ischemic Stroke 2018;
- baseline National Institute of Health Stroke Scale (NIHSS) between 5 and 25;
- pre-stroke modified Rankin Scale (mRS) score 0 or 1;
- Informed consent from the patient or surrogate.

#### 2.2.2 Exclusion criteria

- Intracranial hemorrhage (including parenchymal hemorrhage, intraventricular hemorrhage, subarachnoid hemorrhage, subdural/extradural hematoma, etc.);
- Past history of intracranial hemorrhage;
- Rapid neurological function improvement, NIHSS score less than 5 points;
- Presence of proximal arterial occlusion on computed tomographic angiography(CTA)/magnetic resonance angiography(MRA) (e.g., intracranial internal carotid artery(ICA), middle cerebral artery(MCA)-M1, and vertebrobasilar arteries);
- Massive anterior cerebral infarction identified by CT or MRI (ASPECT < 6 or lesions larger than one third of the territory of the middle cerebral artery);
- Intended to proceed endovascular treatment;
- Pregnant women, or planning to become pregnant during the trial;
- A history of severe head trauma or stroke within 3 months;
- A history of intracranial or spinal surgery within 3 months;
- A history of gastrointestinal or urinary bleeding within 3 weeks;
- two weeks of major surgery;
- Arterial puncture was performed at the hemostasis site that was not easily compressed within 1 week;
- Active visceral bleeding;
- Intracranial tumors, large intracranial aneurysms;
- Aortic arch dissection was found;
- Severe, sustained hypertension (Systolic Blood Pressure >185 mmHg or Diastolic Blood Pressure >110 mmHg);
- Baseline blood glucose of <50mg/dL (2.78 mmol) or >400mg/dL (22.20 mmol);
- Oral warfarin anticoagulant with international normalized ratio(INR)>1.7 or prothrombin time(PT)>15 s;
- Heparin treatment was received within 24 h;
- Thrombin inhibitors or factor Xa inhibitors were used within 48 h;
- Propensity for acute bleeding, including platelet counts of less than 100×109/ L or otherwise;
- Hereditary or acquired bleeding constitution;
- Onset with seizures;
- Severe liver and kidney dysfunction;
- Active and chronic obstructive pulmonary disease or acute respiratory distress syndrome;
- Patients with anemia or polycythemia vera or other situations that require urgent oxygen inhalation;
- Patients with upper gastrointestinal bleeding or nausea or vomiting so that they cannot cooperate with the mask to inhale oxygen;
- Life expectancy < 1 year;
- Patients who could not complete the 90-day follow-up;
- Participation in other clinical trials within 3 months prior to screening;
- Unsuitability or participation in this study as judged by the Investigator may result in subjects being exposed to greater risk.

### 2.3 Study intervention

#### 2.3.1 Randomization

Randomization will be centralized and computer-generated. Eligible participants will be randomly assigned in a 1:1 ratio to the NBO group or the control group.

Randomization will be stratified by age, sex, and time from stroke onset to randomisation, using variable block sizes of 4 to 6. Each participant will receive a unique randomization code corresponding to the assigned intervention.

After randomization, treatment crossover should be avoided whenever possible. Any crossover, treatment noncompliance, or deviation from the assigned intervention will be recorded in the electronic case report form and reviewed before database lock.

#### 2.3.2 Blinding

Because of the nature of oxygen administration, treatment allocation cannot be blinded to treating clinicians or participants. However, endpoint assessment will be blinded. The 90-day functional outcome assessment will be performed by trained assessors who are blinded to treatment allocation. The independent clinical events committee and independent imaging core laboratory will also remain blinded to treatment assignment.

Site staff who are aware of treatment allocation must not disclose the assigned treatment to blinded outcome assessors. Any accidental unblinding will be documented.

#### 2.3.3 Study treatment

Participants in the NBO group will receive 100% oxygen at a flow rate of 10 L/min via a sealed, non-rebreathing oxygen reservoir mask. Oxygen administration will commence simultaneously with the initiation of IVT(tPA; 0.9 mg/kg, maximum dose 90 mg) and continue for a total duration of 4 hours.

Participants in the control group will receive low-flow oxygen therapy at a rate of 1 L/min via a nasal cannula, starting concurrently with IVT(tPA; 0.9 mg/kg, maximum dose 90 mg) and maintained for the same 4-hour period.

Throughout the intervention period, patients will be continuously monitored for oxygen saturation, respiratory rate, and any adverse events. Oxygen delivery will be adjusted or discontinued if oxygen saturation exceeds safety thresholds or if any clinical intolerance occurs.

### 2.4 Study outcomes

#### 2.4.1 Primary efficacy outcome

The primary efficacy outcome is the utility-weighted modified Rankin Scale (UW-mRS) score at 90 days after randomization.The 90-day mRS will be obtained through structured interview by blinded assessors. The mRS score will then be converted to the corresponding utility-weighted mRS value according to prespecified published utility weights^[1]^.Participants who die before the 90-day assessment will not be considered missing. They will be assigned an mRS score of 6 and the corresponding lowest UW-mRS value.

#### 2.4.2 Secondary efficacy outcomes

- Cerebral infarct volume at 24–48 hours.
- Ordinal distribution of mRS at 90 days.
- Proportion of participants with mRS 0–1, 0–2, and 0–3 at 90 days.
- NIHSS score at 4 hours, 24 hours, 72 hours, and 7 days.
- Proportion of participants with neurological improvement at 24 hours.
- Arterial partial pressure of oxygen (PaO2) at the end of oxygen therapy.
- Proportion of participants with mRS 0–1 at 30 days.
- Barthel Index at 30 days and 90 days.
- EQ-5D score at 7 days, 30 days, and 90 days.
- Hospital length of stay.
- Unit costs at 7 days, 30 days, and 90 days.

#### 2.4.3 Safety outcomes

- Stroke-related mortality at 90 days.
- All-cause mortality at 90 days.
- Symptomatic intracranial hemorrhage at 24 hours.
- Asymptomatic intracranial hemorrhage at 24 hours.
- PH2 intracranial hemorrhage at 24 hours.
- Any intracranial hemorrhage at 24 hours.
- Systemic bleeding at 24 hours.
- Early neurological deterioration at 24 hours.
- Oxygen-related adverse events within 90 days.
- Adverse events within 90 days.
- Serious adverse events within 90 days.
- Vital signs at the end of oxygen therapy and at 24 hours, including heart rate, respiratory rate, systolic blood pressure, diastolic blood pressure,and oxygen saturation.
- Arterial blood gas analysis at the end of oxygen therapy, including pH, arterial partial pressure of carbon dioxide (PaCO2), and lactic acid.

Symptomatic intracranial hemorrhage and early neurological deterioration will be defined according to the study protocol. Other safety outcomes will also be assessed according to the definitions and criteria specified in the study protocol.

## 3 Statistical analysis principles

### 3.1 Sample size

A total of 1,230 patients will be enrolled, with approximately 615 participants in each treatment group.This sample size provides 90% power at a two-sided significance level of 0.05 to detect a between-group difference in mean UW-mRS score greater than 20% of the standard deviation in the control group. The assumed mean UW-mRS scores are 0.710 in the NBO group and 0.646 in the control group, with a standard deviation of 0.32. The calculation also allows for approximately 10% loss to follow-up and a 5% crossover rate.

### 3.2 Software

Analysis will be performed using SAS (version 9.4 or above) and R (version 4.5 or above).

### 3.3 Data and Safety Monitoring Board

An independent Data and Safety Monitoring Board (DSMB) was established in accordance with the DSMB charter developed at the initiation of the study. The DSMB was responsible for confidentially reviewing unblinded data on participant safety and trial conduct quality. Based on its reviews, the DSMB advised the Study Steering Committee to continue the study. The Steering Committee and all associated study personnel remained blinded to treatment allocation and study findings throughout the trial. Formal, pre-specified safety data reviews were conducted during the study period. Only the designated unblinded statistician and independent DSMB members were permitted access to unblinded data.

### 3.4 Data sets analyzed

All analyses will be conducted on an intention-to-treat (ITT) principle.The ITT population is all patients randomized regardless of whether they receive study treatment post-randomization according to the protocol.

The per-protocol (PP) population will include randomized participants who meet the main eligibility criteria, receive the assigned treatment according to the protocol, and have no major protocol deviations that could materially affect the assessment of treatment efficacy. Major protocol deviations include key eligibility violations, failure to receive IVT after randomization, planned or performed endovascular treatment despite protocol exclusion, receipt of the wrong oxygen intervention, major noncompliance with oxygen treatment, missing primary outcome data without acceptable adjudication or imputation, or other deviations judged to potentially bias the treatment effect.

The safety population will include all randomized participants who receive any amount of study oxygen therapy. Participants in the safety population will be analyzed according to the treatment actually received.

All major protocol deviations will be reviewed and classified before database lock and before treatment unblinding whenever possible.

### 3.5 Missing data

Every effort will be made to minimize missing data. Participants who die before the 90-day assessment will be assigned an mRS score of 6 and the corresponding lowest UW-mRS score.

If the proportion of missing data for the primary outcome is ≤10%, the primary analysis will be based on observed data, and multiple imputation will be performed as a sensitivity analysis. If the proportion of missing data exceeds 10%, multiple imputation will be used for the primary analysis under the missing-at-random (MAR) assumption.

Secondary outcome analyses will generally be based on observed data, without imputation unless otherwise specified. The extent and patterns of missing data will be summarized and reported.

### 3.6 Multiplicity adjustment

This study does not involve any multiplicity adjustment.

## 4. Planned Analysis

### 4.1 Subject disposition

The flow of patients will be displayed according to a CONSORT diagram^[2]^. The report will include the number of screened patients who met study inclusion criteria and the number of patients who were included; and reasons for exclusion of non-included patients, and also the number of patients who discontinue.

### 4.2 Patients characteristics and baseline comparison

Demographic and baseline clinical characteristics will be summarized by randomized treatment group in the ITT population. These characteristics will include demographic information, medical history, lifestyle factors, neurological assessments, vital signs, laboratory parameters, and other relevant clinical variables collected at baseline. Categorical variables will be presented as frequencies and percentages, with percentages calculated based on the number of participants with available data. Continuous variables will be summarized using mean ± standard deviation (SD) and median (interquartile range [IQR]), as appropriate. No statistical tests will be performed to compare baseline characteristics between treatment groups.

### 4.3 Compliance and protocol deviations

Treatment compliance will be assessed in both groups based on whether participants received the assigned oxygen therapy modality and completed the planned 4-hour treatment. Actual oxygen administration duration will be calculated based on the recorded start and end times of oxygen therapy, minus any documented interruptions. Actual oxygen administration duration and the proportion of participants completing the planned 4-hour treatment will be summarized descriptively by randomized treatment group.

Protocol deviations (PDs) will be categorized as either minor or major based on their impact on the trial’s integrity, the quality and completeness of the data collected, and participants’ rights, safety, and well-being. The type of PD will also be categorized according to these subtypes as recommended in Mohan et al 2016^[3]^.

Prior to datalock, all PDs were categorized as Major or Minor. Major PDs were defined as:

- Randomized though ineligible as study treatment has absolute contraindication.
- Received the wrong treatment.
- Concomitant medication used that had an absolute contraindication, or resulted in the total medication dose being above the maximal recommended dose.
- No patient consent obtained.
- Any other reasons that would jeopardise patient safety.

All other PDs were categorized as minor.

### 4.4 Analysis of the primary efficacy endpoint

#### 4.4.1 Primary analysis

The primary efficacy analysis will compare the 90-day UW-mRS scores between the NBO group and the control group in the ITT population.

If the proportion of missing 90-day UW-mRS scores is ≤10%, the primary analysis will be based on observed data without imputation, and multiple imputation will be performed as a sensitivity analysis. The primary outcome will be analyzed using a general linear model, with treatment group as the main explanatory variable. The model will adjust for age, sex, and time from symptom onset to randomization.

Raw mean and SD of UW-mRS and mean difference and 95%CI between the treatment groups will be provided.A two-sided p-value of less than 0.05 will be considered statistically significant.

If the proportion of missing 90-day UW-mRS scores exceeds 10%, the primary analysis will be based on multiply imputed datasets. Missing 90-day UW-mRS scores will be imputed using the Markov chain Monte Carlo (MCMC) method, with 10 imputations and a random seed of 20261201. Each imputed dataset will be analyzed using the same general linear model described above, adjusting for treatment group, age, sex, and time from symptom onset to randomization. The results will be combined across imputations using Rubin’s rules.

The null hypothesis is that there is no difference in the mean 90-day UW-mRS score between the NBO group and the control group, whereas the alternative hypothesis is that a difference exists between the two groups.

#### 4.4.2 Unadjusted analysis

An unadjusted analysis of the primary outcome will also be performed using a general linear model, without adjustment for age, sex, and time from symptom onset to randomization.

#### 4.4.3 Sensitivity analysis

Sensitivity analyses will be conducted according to the proportion of missing 90-day UW-mRS scores.

If the proportion of missing 90-day UW-mRS scores is ≤10%, multiple imputation will be performed using the Markov chain Monte Carlo (MCMC) method, with 10 imputations and a random seed of 20261202. Each imputed dataset will be analyzed using the same general linear model as in the primary analysis, adjusting for treatment group, age, sex, and time from symptom onset to randomization. The results will be combined across imputations using Rubin’s rules.

If the proportion of missing 90-day UW-mRS scores exceeds 10%, a complete-case analysis will be performed, including only participants with available 90-day UW-mRS scores. The analysis will use the same general linear model as in the primary analysis, adjusting for treatment group, age, sex, and time from symptom onset to randomization.

#### 4.4.4 Subgroup analysis

Prespecified subgroup analyses will be conducted to explore whether the treatment effect on the primary outcome differs across clinically relevant subgroups. The analysis for each subgroup will be performed by adding the subgroup variable as well as its interaction with the intervention as fixed effects to the main model. Subgroups where there are fewer than 20% of participants will not be included in forest plot graphics given that the data are not informative due to the small sample size.

The following subgroups will be considered:

- Age ( <70 years old or ≥70 years old)
- Sex (male or female)
- Time from stroke onset to randomisation ( <3 hours or 3-4.5 hours)
- Baseline NIHSS score (<10 points or ≥ 10 points)
- Medical history (hypertension, diabetes mellitus)

### 4.5 Analysis of secondary efficacy endpoints

Secondary efficacy outcomes will be analyzed using both unadjusted and adjusted approaches.

For unadjusted comparisons, continuous variables will be analyzed using the Student’s t-test or Wilcoxon rank-sum test, as appropriate, while categorical variables will be compared using the chi-square test or Fisher’s exact test. Risk ratios and risk differences with corresponding 95% confidence intervals will also be estimated.

For adjusted analyses, linear, logistic, or ordinal regression models will be applied according to the type of outcome, incorporating the same adjustment covariates as those used in the primary efficacy analysis.

### 4.6 Analysis of safety endpoints

Safety analyses will be conducted in the safety population, with participants analyzed according to the treatment received.

Adverse events, serious adverse events, and other safety outcomes will be summarized by treatment group using descriptive statistics, including frequencies and percentages.

Vital signs and laboratory parameters will be summarized descriptively by treatment group at baseline and follow-up visits. Changes from baseline will also be summarized by treatment group, and between-group comparisons will be performed using appropriate statistical methods, as applicable.

## 5. Ethics Approval

The OPENS-3 trial was approved by the Ethics Committee of Xuanwu Hospital of Capital Medical University (Approval No. [2023 (060)]).

Ethics approval was obtained from the respective ethics committees of all participating centers, as required. The trial was conducted in accordance with the Declaration of Helsinki and applicable ethical guidelines.

## Data Availability

The data supporting the findings of this study are available from the corresponding author upon reasonable request, subject to appropriate institutional and ethical approvals.

